# Toward an Electrophysiological World Model: A Proof-of-Concept Study of Atrial Pacing Responses

**DOI:** 10.64898/2026.12.14.26370478

**Authors:** Masato Shimizu, Makoto Suzuki, Mitsuhiro Nishizaki, Tetsuo Sasano

**Affiliations:** Department of Cardiology, Yokohama Minami Kyosai Hospital, Yokohama, Japan; Odawara Cardiovascular Hospital, Odawara, Japan; Department of Cardiovascular Medicine, Institute of Science Tokyo, Tokyo, Japan

**Keywords:** World model, electrophysiological study, supraventricular tachycardia, intracardiac electrogram, machine learning, virtual electrophysiology

## Abstract

We evaluated a proof-of-concept framework toward a cardiac electrophysiological world model by predicting atrial pacing responses at three levels: rhythm, cycle length (CL), and waveform. The Leipzig dataset provided 371 atrial pacing events from 18 patients, including 37 supraventricular tachycardia (SVT) events. In two patients, personalized strict-online prediction combining pacing actions and pre-pacing electrograms achieved a pooled area under the receiver operating characteristic curve (AUROC) of 0.739, although the benefit of personalization varied between patients. In an exploratory evaluation of 19 SVT events in a patient excluded from model fitting, predicted and observed CLs were moderately correlated (r = 0.527), with systematic overestimation (mean absolute error, 47.5 ms). Combining predicted CLs with pre-pacing ventricular electrogram morphology enabled rate-conditioned waveform synthesis, achieving a median locally aligned morphology correlation of 0.713 (interquartile range, 0.611–0.915). Although exploratory and limited to selected response components, these findings support the feasibility of action-conditioned electrophysiological modeling as an initial step toward virtual electrophysiology.

## INTRODUCTION

World models represent how an observed state evolves in response to an action, enabling prediction or generation of subsequent states.^1,2^ A surface electrocardiogram (ECG) world model has recently been proposed for pharmacological intervention simulation.^3^

Electrophysiological study (EPS) provides a particularly suitable setting for world modeling. Intracardiac electrograms characterize the current electrophysiological state, pacing constitutes an explicit and parameterized action, and subsequent recordings capture the resulting state transition.^4-6^ Pacing responses can therefore be represented at multiple levels, extending beyond binary arrhythmia induction to quantitative rhythm characteristics and physiological waveforms.

As a proof of concept toward a cardiac electrophysiological world model, we investigated atrial pacing responses at three levels: supraventricular tachycardia (SVT) inducibility using cross-patient and personalized strict-online prediction, post-pacing SVT cycle-length prediction, and rate-conditioned intracardiac waveform synthesis. This framework represents an initial step toward virtual electrophysiology.

## METHODS

### Study design and data source

This retrospective computational study formulated atrial pacing as an action-conditioned state transition (Figure 1). We used the publicly available Leipzig Heart Center ECG-Database (PhysioNet).^7,8^ Atrial pacing episodes containing at least five stimuli were identified from pacing markers. Five-second recordings before and after pacing defined the pre- and post-pacing states. Pre-pacing signals comprised right ventricular apical (RVA12) and distal coronary sinus (CS12) electrograms and surface lead I. Two cardiologists classified post-pacing rhythms as SVT, non-SVT, or indeterminate. Institutional ethics review and approval were deemed unnecessary because publicly available, de-identified data were used.

**Figure 1.**
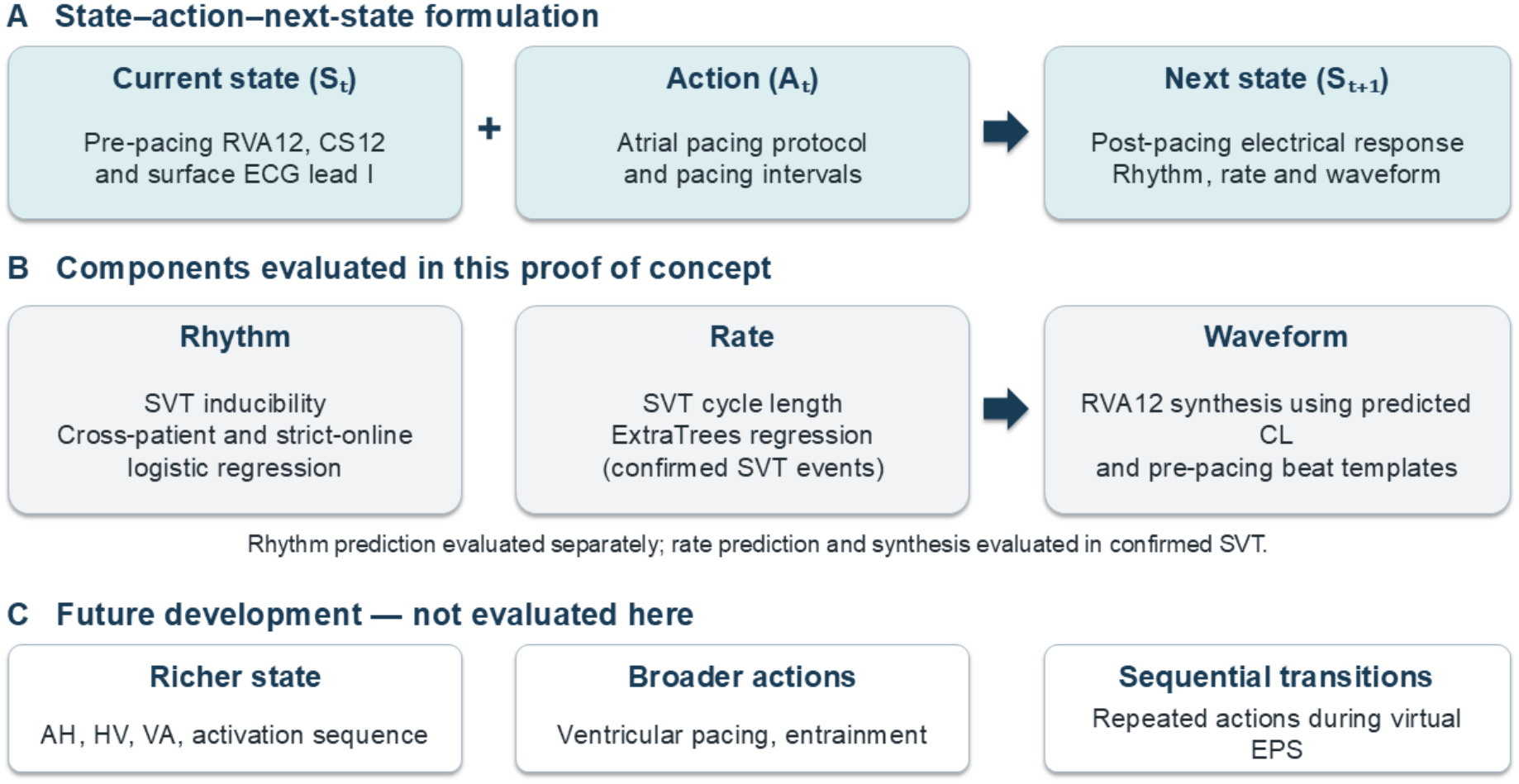
Conceptual framework toward a cardiac electrophysiological world model. (A) State–action–next-state formulation of electrophysiological responses to pacing. Pre-pacing electrograms represent the current state, pacing constitutes the action, and post-pacing recordings represent the resulting state. (B) Three complementary components evaluated in the present proof-of-concept study: SVT inducibility prediction, post-pacing cycle-length prediction, and rate-conditioned waveform synthesis. Rhythm prediction was evaluated separately, whereas predicted cycle lengths were used for waveform synthesis. (C) Future development along three dimensions: richer state representation, a broader action space, and multistep state-transition prediction toward virtual electrophysiology. AH, atrial–His interval; HV, His–ventricular interval; VA, ventriculoatrial interval; CL, cycle length; CS12, distal coronary sinus bipolar electrogram; ECG, electrocardiogram; EGM, electrogram; EPS, electrophysiological study; RVA12, right ventricular apical bipolar electrogram; SVT, supraventricular tachycardia.

### SVT inducibility prediction

Pacing actions were represented by protocol categories and pacing intervals, and pre-pacing electrograms (Pre-EGM) by 24 statistical waveform features. Three L2-regularized logistic regression models were compared:

Action-only (M1), Pre-EGM-only (M2), and Action + Pre-EGM (M3). In patients x001 and x002, cross-patient models excluded the target patient from training, whereas personalized strict-online models were sequentially retrained using only preceding within-patient events. Both approaches were evaluated on matched events.

### Cycle-length prediction and waveform synthesis

Regression models were trained on 18 SVT events from 11 patients and evaluated on 19 confirmed SVT events in x001, excluded from model fitting and preprocessing. ExtraTrees was selected for waveform synthesis based on the highest Pearson correlation in this exploratory comparison. Post-pacing RVA12 waveforms were deterministically synthesized from event-specific pre-pacing beats, preserving local ventricular morphology while adapting beat intervals to the predicted cycle length (CL). Neither actual post-pacing waveforms nor actual CLs were used during synthesis.

### Performance evaluation

SVT prediction was assessed using the area under the receiver operating characteristic curve (AUROC), area under the precision–recall curve (AUPRC), and Brier score. CL prediction was evaluated using correlation coefficients and mean absolute error (MAE). Paired bootstrap analysis and within-patient Pre-EGM permutation assessed model performance differences and event-specific predictive information. Waveform similarity was assessed using Pearson correlation between median beat templates within a ±55-ms window after local temporal alignment allowing shifts of up to ±20 ms. Detailed analytical procedures are provided in the Supplementary Methods.

## RESULTS

Of 385 atrial pacing events from 18 patients, 371 had definitive outcomes, including 37 SVT events (10.0%; Supplementary Table S1).

### SVT inducibility prediction

Cross-patient and personalized strict-online predictions were compared in 59 matched events, including 24 SVT events, from two patients (Table 1 and Supplementary Figure S1). Personalization improved discrimination for the combined model in x001 but not in x002. In pooled personalized prediction, incorporating Pre-EGM features improved AUROC and AUPRC compared with the Action-only model. Paired bootstrap confidence intervals excluded zero for improvements in AUPRC, but not for AUROC or Brier score. Both Pre-EGM-containing models outperformed their corresponding within-patient permutation models across all three performance metrics (empirical P = 0.005 for each), supporting event-specific predictive information in pre-pacing recordings (Supplementary Table S2).

**Table 1.** Cross-patient and personalized SVT prediction.

| **Model** | **AUROC** | **AUPRC** | **Brier score** |
|---|---|---|---|
| **x001: Cross-patient (N = 44; SVT = 18)** |  |  |  |
| M1: Action-only | 0.355 | 0.329 | 0.271 |
| M2: Pre-EGM-only | 0.786 | 0.795 | 0.195 |
| M3: Action + Pre-EGM | 0.671 | 0.595 | 0.234 |
| **x001: Personalized strict-online (N = 44; SVT = 18)** |  |  |  |
| M1: Action-only | 0.620 | 0.451 | 0.258 |
| M2: Pre-EGM-only | 0.756 | 0.794 | 0.208 |
| M3: Action + Pre-EGM | 0.791 | 0.796 | 0.219 |
| **x002: Cross-patient (N = 15; SVT = 6)** |  |  |  |
| M1: Action-only | 0.833 | 0.796 | 0.185 |
| M2: Pre-EGM-only | 0.833 | 0.692 | 0.398 |
| M3: Action + Pre-EGM | 0.870 | 0.831 | 0.396 |
| **x002: Personalized strict-online (N = 15; SVT = 6)** |  |  |  |
| M1: Action-only | 0.704 | 0.565 | 0.248 |
| M2: Pre-EGM-only | 0.519 | 0.516 | 0.283 |
| M3: Action + Pre-EGM | 0.630 | 0.537 | 0.280 |
| **Pooled personalized strict-online (N = 59; SVT = 24)** |  |  |  |
| M1: Action-only | 0.639 | 0.472 | 0.256 |
| M2: Pre-EGM-only | 0.712 | 0.751 | 0.227 |
| M3: Action + Pre-EGM | 0.739 | 0.669 | 0.235 |

Cross-patient and personalized predictions were evaluated on the same events within each patient. Cross-patient models were trained with the target patient excluded, whereas personalized strict-online models used only preceding events from the same patient. Pooled personalized results represent event-level predictions combined across x001 and x002. AUPRC was calculated as average precision. Higher AUROC and AUPRC and lower Brier scores indicate better performance.
AUROC, area under the receiver operating characteristic curve; AUPRC, area under the precision–recall curve; EGM, electrogram; Pre-EGM, pre-pacing electrogram features; SVT, supraventricular tachycardia.

### Post-pacing cycle-length prediction

ExtraTrees achieved the highest Pearson correlation in the exploratory comparison of regression models. Across 19 SVT events in x001, predicted and observed CLs were moderately correlated (Pearson r = 0.527; Spearman ρ = 0.550), although predicted CLs were systematically overestimated (MAE, 47.5 ms; Figure 2A). Pearson correlations remained positive across all 100 random seeds (Supplementary Table S3).

**Figure 2.**
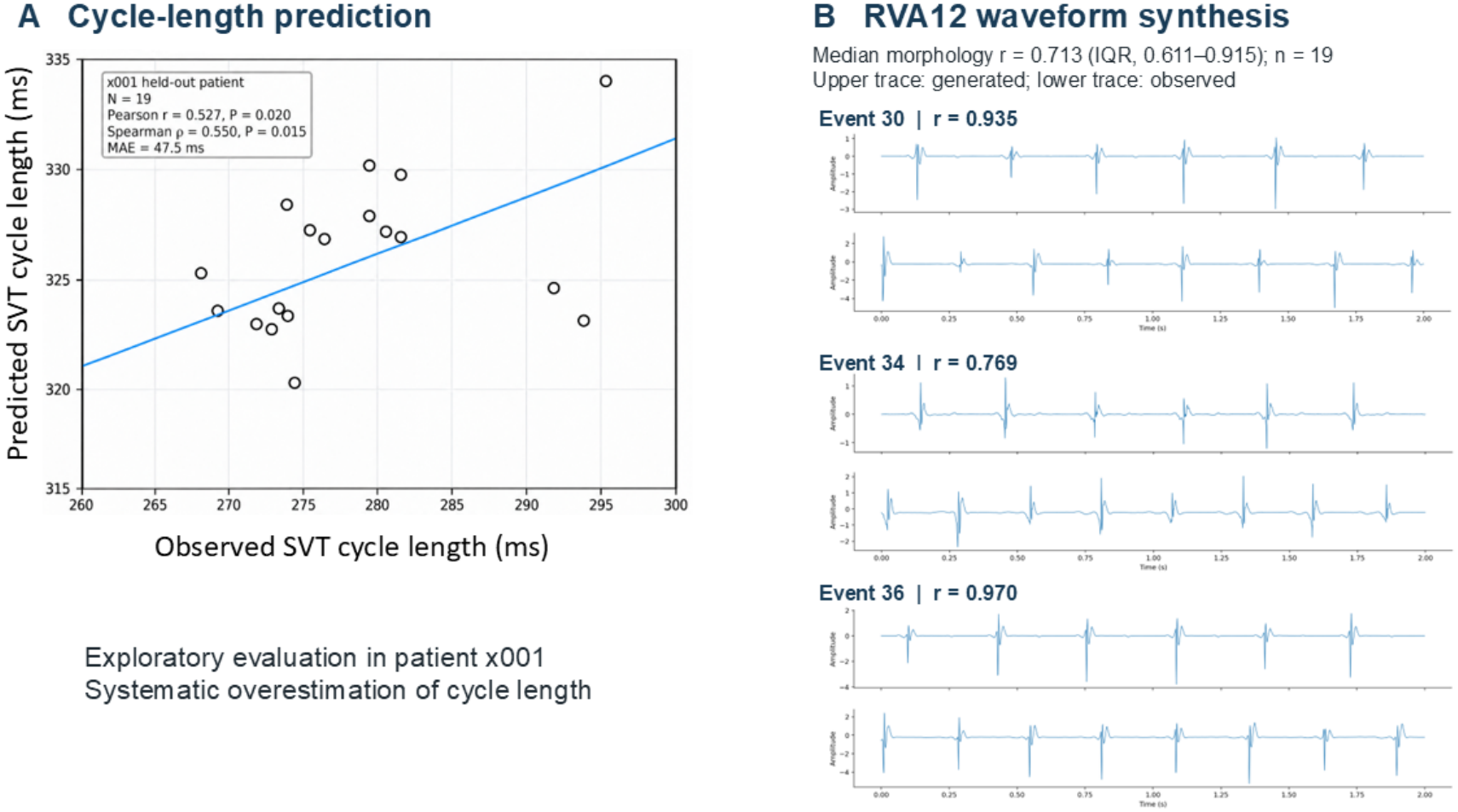
Post-pacing cycle-length prediction and rate-conditioned waveform synthesis. (A) Observed and predicted post-pacing SVT cycle lengths in 19 events from patient x001. The ExtraTrees regressor was trained on 18 SVT events from 11 other patients. Patient x001 was excluded from model fitting and preprocessing but was used for exploratory model selection. Correlation P values are unadjusted and exploratory. (B) Representative synthesized and actual post-pacing right ventricular apical bipolar electrograms (RVA12) from three SVT events. Waveforms were synthesized using event-specific pre-pacing morphology and predicted cycle lengths, without using actual post-pacing waveforms or cycle lengths during synthesis. Morphological similarity was quantified by Pearson correlation between median beat templates within a ±55-ms window after local temporal alignment allowing shifts of up to ±20 ms. These correlations represent local morphological similarity rather than full-waveform temporal agreement. Amplitude scales differ between synthesized and actual recordings. SVT, supraventricular tachycardia; CL, cycle length; IQR, interquartile range; RVA12, right ventricular apical bipolar electrogram.

### Rate-conditioned waveform synthesis

Post-pacing RVA12 waveforms were synthesized for all 19 SVT events without using actual post-pacing waveforms or CLs during synthesis. The median locally aligned morphology correlation between synthesized and actual waveforms was 0.713 (interquartile range, 0.611–0.915). Representative waveforms are shown in Figure 2B. Local ventricular morphology was partially reproduced, although rhythm rates remained subject to systematic CL prediction error.

## DISCUSSION

This proof-of-concept study explored action-conditioned electrophysiological modeling at three levels: rhythm, rate, and waveform. Unlike conventional arrhythmia classification, the objective was to predict the electrophysiological response following a specified intervention.

Pre-pacing electrograms provided additional predictive information in the two patients evaluated. Within-patient permutation analysis supported event-specific information rather than merely stable patient characteristics, although temporal procedural effects could also contribute. The strict-online approach illustrates how predictions could be updated as pacing responses accumulate during EPS. However, the benefit of personalization varied between patients, suggesting the need for models combining cross-patient learning with patient-specific adaptation.

Post-pacing cycle-length prediction captured some event-to-event variation but showed substantial systematic error. Combining predicted cycle length with pre-pacing ventricular morphology enabled rate-conditioned waveform synthesis without directly learning post-pacing morphological changes. This decomposition provides an interpretable representation of selected components of the subsequent electrophysiological state. Several limitations warrant consideration. The small cohort drawn from a pediatric and congenital heart disease database, unequal event distribution, personalized evaluation in only two patients, and exploratory model selection in a single target patient limit generalizability. Statistical electrogram features did not explicitly represent electrophysiological mechanisms, and permutation disrupted temporal dependence. Furthermore, rhythm prediction was evaluated separately from cycle-length prediction and subsequent waveform synthesis, rather than as a fully integrated system. Responses to untested interventions and multistep state transitions were not evaluated.

Future development should address three dimensions: richer state representation, including conduction intervals and multichannel activation patterns; a broader action space, including ventricular pacing and entrainment; and sequential prediction in which a predicted state becomes the starting point for the next intervention. Such developments could extend the present framework toward virtual EPS and patient-specific electrophysiological digital twins.^9,10^

## CONCLUSIONS

Pre-pacing electrograms provided event-specific predictive information for SVT induction. Predicted cycle lengths enabled rate-conditioned waveform synthesis using pre-pacing morphology. These findings support the feasibility of modeling selected electrophysiological response components as a proof of concept toward a cardiac electrophysiological world model. Further validation of generalizability and multistep state transitions is required.

## Supporting information

Supplementary_files_ver05.pdf

## Data Availability

The original data used in this study are publicly available from the Leipzig Heart Center ECG-Database on PhysioNet (https://physionet.org/content/leipzig-heart-center-ecg/1.0.0/). Data derived from the present study are available from the corresponding author upon reasonable request.

https://physionet.org/content/leipzig-heart-center-ecg/1.0.0/?utm_source=chatgpt.com

## ACKNOWLEDGMENTS

None.

## AUTHOR CONTRIBUTIONS

Masato Shimizu conceived and designed the study, performed the data analysis, and drafted the manuscript. Makoto Suzuki critically revised the manuscript. Mitsuhiro Nishizaki provided technical expertise and conceptual guidance. Tetsuo Sasano contributed to data interpretation and critical discussion. All authors reviewed and approved the final manuscript.

## REFERENCES

1. Ha D, Schmidhuber J. Recurrent world models facilitate policy evolution. Adv Neural Inf Process Syst 2018; 31:2451–2463.

2. Hafner D, Pasukonis J, Ba J, Lillicrap T. Mastering diverse control tasks through world models. Nature 2025; 640:647–653.

3. Chen Z, Wang Y, Cui S, Zhang Y, Zhang C, Ren T, et al. ECG-WM: A physiology-informed ECG world model for clinical intervention simulation. arXiv [Preprint] 2026; 2605.17580. doi:10.48550/arXiv.2605.17580.

4. Brugada J, Katritsis DG, Arbelo E, Arribas F, Bax JJ, Blomström-Lundqvist C, et al. 2019 ESC Guidelines for the management of patients with supraventricular tachycardia. Eur Heart J 2020; 41:655–720.

5. Page RL, Joglar JA, Caldwell MA, Calkins H, Conti JB, Deal BJ, et al. 2015 ACC/AHA/HRS guideline for the management of adult patients with supraventricular tachycardia: A report of the American College of Cardiology/American Heart Association Task Force on Clinical Practice Guidelines and the Heart Rhythm Society. Circulation 2016; 133:e506–e574.

6. Veenhuyzen GD, Quinn FR, Wilton SB, Clegg R, Mitchell LB. Diagnostic pacing maneuvers for supraventricular tachycardia: Part 1. Pacing Clin Electrophysiol 2011; 34:767–782.

7. Pollard T, Moody B, Lehman LW, Gow B, Fernandes C, Xie C, et al. PhysioNet as a global platform for biomedical research. Nat Health 2026; 1:792–795.

8. Klehs S, Franke D, Alhamad B, Gebauer R, Teich L, Dähnert I, et al. Leipzig heart center ECG-database: Arrhythmias in children and patients with congenital heart disease. Physiol Meas 2026; 47:085024.

9. Gillette K, Gsell MAF, Prassl AJ, Karabelas E, Reiter U, Reiter G, et al. A framework for the generation of digital twins of cardiac electrophysiology from clinical 12-leads ECGs. Med Image Anal 2021; 71:102080.

10. Bhagirath P, Strocchi M, Bishop MJ, Boyle PM, Plank G. From bits to bedside: Entering the age of digital twins in cardiac electrophysiology. Europace 2024; 26:euae295.

