## Supplementary_files_ver05.pdf for "Toward an Electrophysiological World Model: A Proof-of-Concept Study of Atrial Pacing Responses": Supplementary_files_ver05.pdf

### Supplementary Files: Index

#### Supplementary Methods

**1. Data source and pacing-event definition**

**2. State and action representation**

**3. SVT inducibility prediction**

**4. Bootstrap and permutation analysis**

**5. Post-pacing cycle-length prediction**

**6. Rate-conditioned waveform synthesis and evaluation**

#### Supplementary Figure

**Figure S1. Receiver operating characteristic and precision–recall curves for SVT prediction**

#### Supplementary Tables

**Table S1. Patient-level cohort**

**Table S2. Pooled personalized strict-online SVT prediction and within-patient permutation analysis**

**Table S3. Exploratory prediction of post-pacing SVT cycle length in patient x001**

### Supplementary Methods

#### 1. Data source and pacing-event definition

The Leipzig Heart Center ECG-Database (PhysioNet, version 1.0.0; doi:10.13026/7a4j-vn37) contains recordings from 39 patients, including 29 pediatric patients and 10 adults with congenital heart disease. WaveForm DataBase (WFDB) recordings include intracardiac electrograms, surface ECGs, pacing markers, and rhythm annotations sampled at approximately 977 Hz.

Consecutive atrial pacing markers (/A) separated by $\leq 2$ s were grouped into a single episode. Episodes containing at least five stimuli were eligible. The 5-s periods immediately before pacing onset and after the final pacing marker defined the pre- and post-pacing periods, respectively. Indeterminate and unannotated outcomes were excluded from prediction analyses.

#### 2. State and action representation

Eight statistical descriptors were extracted from each pre-pacing recording of RVA12, CS12, and surface ECG lead I: mean, standard deviation, root mean square, mean absolute amplitude, peak-to-peak amplitude, mean absolute successive difference, zero-crossing proportion, and lag-1 autocorrelation. This yielded 24 waveform features per event. Zero crossings were calculated after median centering for SVT classification and mean centering for cycle-length (CL) regression.

Pacing actions were represented by one-hot-encoded protocol categories and three continuous variables: burst CL, S1 CL, and S1–S2 interval. Pacing site was not included as a predictor.

#### 3. SVT inducibility prediction

All classification models used L2-regularized logistic regression ($C = 0.10$, liblinear solver, balanced class weights, maximum 5,000 iterations, random seed 42). Missing values were imputed using training-set medians, with missingness indicators added for features containing missing values in the training set. Features were standardized using training-set means and standard deviations.

Cross-patient models were trained on all definitive-outcome events excluding the target patient. Patient identity was not included as a predictor.

For personalized strict-online prediction, events were ordered chronologically. Prediction began after at least 10 preceding events were available, including at least one SVT and five non-SVT events. At each eligible event, the complete preprocessing and classification pipeline was refitted using only preceding within-patient observations.

#### 4. Bootstrap and permutation analysis

AUPRC was calculated as average precision. For pooled personalized predictions, 95% confidence intervals for performance metrics and between-model differences were estimated using 5,000 outcome-stratified paired event bootstrap draws of fixed predictions (seed 52). These intervals quantify event-level uncertainty conditional on the two evaluated patients.

For permutation analysis, complete 24-dimensional Pre-EGM feature vectors were randomly shuffled within each patient, preserving their joint feature distribution while disrupting event-specific and temporal correspondence. Pacing actions, outcomes, event order, and prediction eligibility remained unchanged.

The complete strict-online pipeline was refitted for each of 200 permutations (seed 42). Empirical P values were calculated as $(k + 1)/201$, where $k$ was the number of permutations achieving performance at least as favorable as observed.

#### 5. Post-pacing cycle-length prediction

Regression models used 31 predictors comprising 24 waveform features, three pacing intervals, and four protocol indicators (S1, burst, S1S2, and uncertain).

Observed SVT CL was determined from post-pacing RVA12 recordings after 5–40 Hz band-pass filtering and local ventricular electrogram peak detection. The median interval between valid consecutive peaks (180–800 ms) defined the event-level CL.

Regression algorithms are listed in Supplementary Table S3. Missing values were imputed using development-training-set medians, with standardization applied when required by the algorithm. ExtraTrees used 500 trees, random seed 42, and otherwise default scikit-learn settings, without standardization or additional missingness indicators.

Performance was assessed using Pearson and Spearman correlations, MAE, and root mean squared error (RMSE). Correlation P values were two-sided and unadjusted for multiple comparisons.

ExtraTrees was selected based on the highest Pearson correlation in x001. Although x001 was excluded from fitting and preprocessing, this selection was exploratory rather than independently validated. Algorithmic variability was assessed across 100 random seeds (0–99) using fixed training and evaluation datasets.

#### 6. Rate-conditioned waveform synthesis and evaluation

Multiple ventricular beats were extracted from each event’s 5-s pre-pacing RVA12 recording to construct an event-specific beat bank. The local ventricular electrogram core was preserved, while surrounding segments were temporally adapted to the model-predicted CL. Beats were deterministically assembled, retaining observed pre-pacing beat-to-beat variation without artificial noise or random timing jitter.

No separate model was trained to predict post-pacing morphology. Neither actual post-pacing waveforms nor actual post-pacing CLs were used during synthesis.

Morphological similarity was quantified using Pearson correlation between synthesized and actual median beat templates within a ±55-ms window after local temporal alignment allowing shifts of up to ±20 ms. Event-level correlations were summarized using the median and interquartile range. This metric describes locally aligned ventricular morphology rather than full-waveform temporal agreement or CL prediction accuracy.

### Figure S1: Receiver operating characteristic and precision–recall curves for SVT prediction

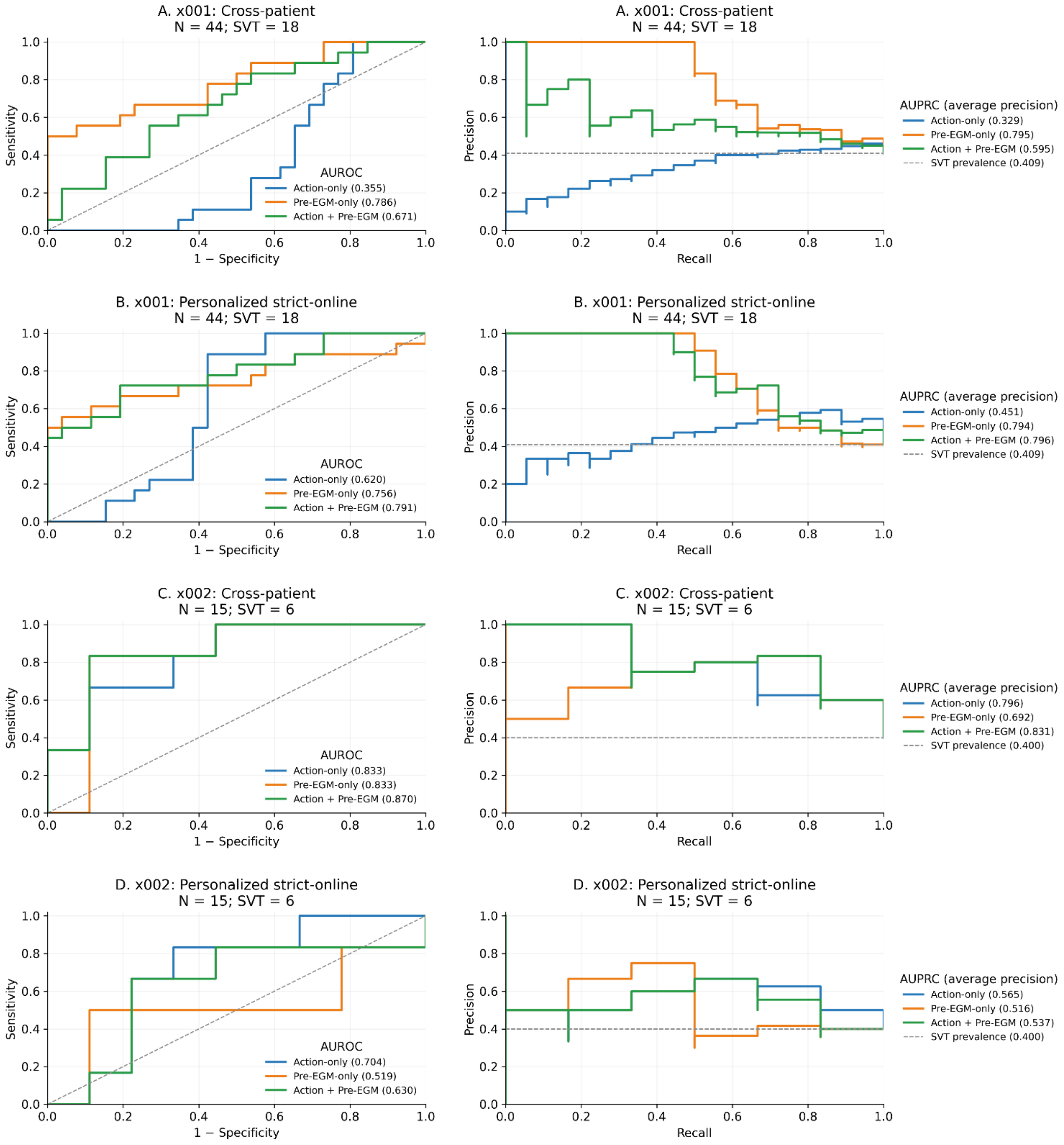


Receiver operating characteristic (ROC; left) and precision–recall (PR; right) curves for (A) cross-patient prediction in x001, (B) personalized strict-online prediction in x001, (C) cross-patient prediction in x002, and (D) personalized strict-online prediction in x002. Three input configurations were compared: Action-only, Pre-EGM-only, and Action + Pre-EGM. Both prediction strategies were evaluated on matched events within each patient.

Dashed diagonal lines in ROC plots indicate chance-level discrimination, and dashed horizontal lines in PR plots indicate SVT prevalence.

AUROC, area under the receiver operating characteristic curve; AUPRC, area under the precision–recall curve; EGM, electrogram; SVT, supraventricular tachycardia.

**Table S1: Patient-level cohort**

| ID | Total events | Analyzable events | SVT events | S1 | Burst | S1–S2 | Uncertain protocol | Personalized analysis |
| --- | --- | --- | --- | --- | --- | --- | --- | --- |
| x001 | 56 | 54 | 19 | 53 | 3 | 0 | 0 | Yes |
| x002 | 31 | 29 | 7 | 27 | 2 | 0 | 2 | Yes |
| x003 | 36 | 35 | 1 | 26 | 9 | 0 | 1 | No |
| x004 | 86 | 84 | 0 | 66 | 15 | 3 | 2 | No |
| x006 | 79 | 79 | 1 | 73 | 6 | 0 | 0 | No |
| x008 | 24 | 24 | 0 | 22 | 2 | 0 | 0 | No |
| x009 | 1 | 1 | 1 | 1 | 0 | 0 | 0 | No |
| x0010 | 8 | 8 | 1 | 8 | 0 | 0 | 0 | No |
| x0011 | 2 | 2 | 1 | 0 | 0 | 2 | 0 | No |
| x0015 | 1 | 1 | 1 | 0 | 1 | 0 | 0 | No |
| x0016 | 21 | 20 | 0 | 18 | 2 | 0 | 1 | No |
| x0019 | 1 | 1 | 1 | 0 | 0 | 1 | 0 | No |
| x0020 | 6 | 2 | 0 | 2 | 0 | 0 | 4 | No |
| x0021 | 5 | 5 | 1 | 5 | 0 | 0 | 0 | No |
| x0023 | 5 | 5 | 0 | 5 | 0 | 0 | 0 | No |
| x0024 | 13 | 11 | 2 | 10 | 1 | 0 | 2 | No |
| x0028 | 1 | 1 | 1 | 1 | 0 | 0 | 0 | No |
| x0029 | 9 | 9 | 0 | 9 | 0 | 0 | 0 | No |
| Total | 385 | 371 | 37 | 326 | 41 | 6 | 12 | 2 patients |

Analyzable events had definitive SVT or non-SVT outcomes. Twelve indeterminate and two unannotated events were excluded. Protocol counts refer to all 385 extracted events. Personalized strict-online analysis included 59 eligible evaluation events from x001 and x002. Patient identifiers follow the source dataset.

SVT, supraventricular tachycardia.

### Table S2. Pooled personalized strict-online SVT prediction and within-patient permutation analysis

#### A. Pooled model performance in x001 and x002

| Model | N | SVT, n | AUROC (95% CI) | AUPRC (95% CI) | Brier score (95% CI) |
|---|---|---|---|---|---|
| Action-only (M1) | 59 | 24 | 0.6393 (0.4964–0.7786) | 0.4718 (0.3959–0.6430) | 0.2556 (0.2209–0.2929) |
| Pre-EGM-only (M2) | 59 | 24 | 0.7119 (0.5547–0.8524) | 0.7513 (0.6177–0.8721) | 0.2269 (0.1712–0.2854) |
| Action + Pre-EGM (M3) | 59 | 24 | 0.7393 (0.5964–0.8643) | 0.6693 (0.5317–0.8534) | 0.2347 (0.1760–0.2984) |

#### B. Paired bootstrap differences between pooled model metrics

| Comparison | Metric | Observed difference | Mean bootstrap difference | 95% CI |
|---|---|---|---|---|
| M3 − M1 | AUROC | +0.1000 | +0.0990 | −0.0583 to +0.2667 |
| M3 − M1 | AUPRC | +0.1975 | +0.1926 | +0.0278 to +0.3671 |
| M3 − M1 | Brier score | −0.0209 | −0.0208 | −0.0653 to +0.0266 |
| M2 − M1 | AUROC | +0.0726 | +0.0714 | −0.1262 to +0.2738 |
| M2 − M1 | AUPRC | +0.2796 | +0.2542 | +0.0697 to +0.4184 |
| M2 − M1 | Brier score | −0.0287 | −0.0287 | −0.0836 to +0.0268 |
| M3 − M2 | AUROC | +0.0274 | +0.0276 | −0.0286 to +0.0893 |
| M3 − M2 | AUPRC | −0.0821 | −0.0615 | −0.1606 to +0.0243 |
| M3 − M2 | Brier score | +0.0078 | +0.0079 | −0.0126 to +0.0282 |

#### C. Within-patient Pre-EGM permutation analysis

| Model | Metric | Observed | Permutation mean ± SD | Permutation 2.5th–97.5th percentiles | Empirical P |
|---|---|---|---|---|---|
| Pre-EGM-only (M2) | AUROC | 0.7119 | 0.4950 ± 0.0738 | 0.3652–0.6191 | 0.0050 |
| Pre-EGM-only (M2) | AUPRC | 0.7513 | 0.4462 ± 0.0589 | 0.3464–0.5640 | 0.0050 |
| Pre-EGM-only (M2) | Brier score | 0.2269 | 0.2794 ± 0.0197 | 0.2463–0.3177 | 0.0050 |

| | | | | | |
|---|---|---|---|---|---|
| Action + Pre-EGM (M3) | AUROC | 0.7393 | 0.5697 ± 0.0569 | 0.4678–0.6668 | 0.0050 |
| Action + Pre-EGM (M3) | AUPRC | 0.6693 | 0.4621 ± 0.0451 | 0.3859–0.5537 | 0.0050 |
| Action + Pre-EGM (M3) | Brier score | 0.2347 | 0.2778 ± 0.0180 | 0.2477–0.3157 | 0.0050 |

Analyses included 59 personalized strict-online evaluation events (24 SVT events) pooled across x001 and x002. Confidence intervals were estimated using 5,000 outcome-stratified paired event bootstrap draws and reflect event-level uncertainty conditional on these two patients. Empirical P values were derived from 200 within-patient permutations of Pre-EGM features. AUPRC was calculated as average precision.

M1, Action-only; M2, Pre-EGM-only; M3, Action + Pre-EGM; EGM, electrogram; SVT, supraventricular tachycardia; AUROC, area under the receiver operating characteristic curve; AUPRC, area under the precision–recall curve; CI, confidence interval; SD, standard deviation.

### Table S3. Exploratory prediction of post-pacing SVT cycle length in patient x001

#### A. Comparison of regression models

| Model | Pearson r | Spearman ρ | MAE, ms | RMSE, ms |
| --- | --- | --- | --- | --- |
| Linear regression | 0.126 | 0.228 | 114.30 | 118.03 |
| Bayesian ridge | 0.241 | 0.437 | 44.28 | 44.99 |
| Ridge, $\alpha = 0.1$ | 0.056 | 0.196 | 115.18 | 118.61 |
| Ridge, $\alpha = 1$ | −0.037 | 0.131 | 100.10 | 102.89 |
| Ridge, $\alpha = 10$ | 0.121 | 0.251 | 55.09 | 56.44 |
| Ridge, $\alpha = 100$ | 0.242 | 0.425 | 44.13 | 44.86 |
| Ridge, $\alpha = 1000$ | 0.220 | 0.431 | 46.29 | 46.97 |
| Lasso, $\alpha = 0.1$ | −0.070 | 0.091 | 150.19 | 154.93 |
| Lasso, $\alpha = 1$ | −0.236 | −0.089 | 88.36 | 91.20 |
| Elastic net, $\alpha = 0.1$ | −0.048 | 0.063 | 101.72 | 104.52 |
| Elastic net, $\alpha = 1$ | 0.110 | 0.244 | 54.29 | 55.62 |
| Huber regression | −0.052 | 0.095 | 114.23 | 117.18 |
| PLS, 2 components | 0.283 | 0.342 | 41.81 | 44.01 |
| PLS, 3 components | 0.215 | 0.266 | 49.00 | 50.89 |
| PLS, 5 components | −0.011 | 0.147 | 70.37 | 72.74 |
| Linear SVR, $C = 1$ | 0.194 | 0.410 | 52.72 | 53.63 |
| Linear SVR, $C = 10$ | −0.059 | 0.058 | 106.36 | 108.63 |
| RBF SVR, $C = 1$ | 0.425 | 0.573 | 39.76 | 40.56 |
| RBF SVR, $C = 10$ | 0.456 | 0.528 | 42.84 | 43.48 |
| RBF SVR, $C = 100$ | 0.375 | 0.471 | 56.98 | 57.66 |
| RBF SVR, $C = 1000$ | 0.370 | 0.489 | 57.78 | 58.49 |
| Polynomial SVR | 0.008 | 0.308 | 40.80 | 41.60 |
| Linear kernel ridge | −0.037 | 0.131 | 224.73 | 225.98 |
| RBF kernel ridge | 0.189 | 0.212 | 81.24 | 98.74 |

| | | | | |
|---|---|---|---|---|
| K-nearest neighbors, k = 3 | 0.499 | 0.538 | 49.76 | 52.37 |
| K-nearest neighbors, k = 5 | 0.130 | 0.316 | 41.44 | 43.25 |
| Decision tree | 0.066 | 0.031 | 30.06 | 31.46 |
| Random forest | 0.346 | 0.249 | 43.64 | 44.52 |
| **ExtraTrees** | 0.527 | 0.550 | 47.53 | 48.03 |
| Gradient boosting | 0.101 | 0.142 | 49.94 | 51.44 |
| AdaBoost | 0.205 | 0.167 | 40.94 | 41.97 |
| Histogram gradient boosting | — | — | 47.08 | 47.77 |
| Gaussian process | 0.400 | 0.495 | 53.44 | 53.97 |

#### B. ExtraTrees performance across 100 random seeds

| Metric | Mean | Median | Range |
|---|---|---|---|
| Pearson r | 0.500 | 0.505 | 0.356–0.604 |
| Spearman ρ | 0.534 | 0.537 | 0.388–0.720 |
| MAE, ms | 47.49 | 47.47 | 45.59–49.32 |

All regression models were evaluated on the same 19 SVT events in patient x001, who was excluded from model fitting and preprocessing. ExtraTrees achieved the highest Pearson correlation and was selected for waveform synthesis. Model comparison was exploratory and did not constitute independent validation of model selection. Correlations were undefined for histogram gradient boosting because its predictions were constant.

ExtraTrees performance across 100 random seeds (0–99) reflects algorithmic variability conditional on fixed training and evaluation datasets, rather than uncertainty across patients.

SVT, supraventricular tachycardia; CL, cycle length; MAE, mean absolute error; RMSE, root mean squared error; IQR, interquartile range; PLS, partial least squares; SVR, support vector regression; RBF, radial basis function.
